# Validation of synaptic vesicle glycoprotein 2A imaging as a biomarker for synapse loss in Alzheimer’s disease

**DOI:** 10.64898/2026.12.16.26370517

**Authors:** Declan King, Lauren F. P. Young, Ya Yin Chang, Nikkita Khattar, Scott Gladstein, Kristjan Holt, Laetitia Lemoine, Laura Kulagowska, David R. Bonsall, Lisa A. Wells, Ann Brinkmalm, Henrik Zetterberg, Jane Tulloch, Alireza Atri, Thomas G. Beach, Geidy E. Serrano, Ileana Lorenzini, Barbara B. Bendlin, Diane E. Bovenkamp, Manja Lehmann, Aaron Burstein, Jessica Collins, Timothy R. Hammond, Stéphane Hourcade, R. Matthew Hutchison, Meriel Owen, Sharyn L. Rossi, Ziad S. Saad, Cristian Salinas, Sandra M. Sanabria Bohórquez, David Scott, Daniel G. Smith, Anna Katrin Szardenings, Robby Weimer, Richard E. Carson, Sjoerd J. Finnema, Tara L. Spires-Jones, the Foundation for the National Institutes of Health (FNIH) Biomarkers Consortium SV2A PET Tracer Project Team

## Abstract

Synapse loss correlates with symptom severity in Alzheimer’s disease (AD), driving efforts to identify synaptic biomarkers to track degeneration and treatment response. Positron emission tomography (PET) with SV2A-binding radioligands shows reduced signal in regions affected by pathology, but whether this reflects synapse loss remains unclear. We examined SV2A using high-resolution imaging, mass spectrometry, and radioligand binding in post-mortem brain tissue. We observed loss of SV2A containing synapses in entorhinal cortex of AD brain and strong correlations between SV2A and synaptophysin, a well-validated presynaptic marker across multiple modalities. In five participants who underwent ante-mortem PET imaging followed by tissue donation post-mortem, [¹ F]SynVesT-1 signal in entorhinal cortex and centrum semiovale positively correlated with SV2A-positive synapse density. Convergent multimodal evidence including ante-mortem/post-mortem validation indicates reduced SV2A PET signal reflects synapse loss rather than reduced SV2A protein levels within remaining synapses, supporting its use as a biomarker of synapse density.

## Introduction

During the course of Alzheimer’s disease (AD), the brain undergoes dramatic neurodegeneration that can be detected with magnetic resonance imaging or computed tomography scans. Aggregates of amyloid-beta in extracellular plaques, and of tau in neurofibrillary tangles, accumulate in vulnerable brain regions. Changes in these protein levels can now be detected using cerebrospinal fluid and blood biomarkers, as well as positron emission tomography (PET) with highly selective radioligands. However, the strongest pathological correlate of dementia symptoms in AD is loss of synapses measured post-mortem,^1–4^ and no validated method currently exists to measure synapse density in the living human brain. Developing a reliable marker of synapse loss is essential for tracking disease progression and evaluating whether therapeutic interventions preserve synaptic integrity.

Synaptic proteins can be detected in CSF of individuals with AD; however, lumbar puncture is invasive, does not provide region-specific information, and there is no consensus on which analytes best reflect synapse loss in the brain.^3,5^ Recent advances in PET imaging show promising results for detecting the presynaptic protein, synaptic vesicle glycoprotein 2A (SV2A)^6^. Quantitative SV2A PET studies show reduced signal in AD across regions previously demonstrated to undergo synapse loss in post-mortem analyses^7–11^. Notably, lower SV2A PET signal correlates with cognitive decline in early AD ^12^ Although region-specific synapse loss in AD has been well-validated by many post-mortem experiments, studies examining changes in SV2A protein and radioligand binding in AD brain tissue to validate whether changes in SV2A PET accurately reflect synapse loss remain scarce^13^. Reduced PET signal may arise from synapse loss, loss of SV2A protein within remaining synapses, or both. In 2024, Bavarsad and colleagues used the intensity of SV2A immunohistochemical staining as a proxy for synapse density and identified a loss of SV2A staining in the entorhinal cortex, hippocampus, frontal cortex, and temporal cortex in AD.^14^ Kumar et al. showed lower SV2A radioligand binding in brain homogenates from the hippocampus of AD patients compared to control.^15^ However, these studies did not directly quantify synapse density.

In this study, we investigated the biological basis of the SV2A PET signal in AD using a multimodal post-mortem approach that incorporated high-resolution synaptic imaging, radioligand binding assays, targeted mass spectrometry, and immunoassays. Further, we present five cases with both *in vivo* PET imaging and post-mortem synapse quantification from the same individuals, enabling a direct comparison of SV2A PET signal with regional synapse density.

## Results

Immunogold electron microscopy of samples from entorhinal cortex confirmed that SV2A protein is specifically located in presynaptic vesicles in both AD and sex and age-matched control brain samples (**Fig. 1A**). Array tomography imaging (n=20 AD, n=15 control) demonstrated colocalization between SV2A staining and synaptophysin, a known reliable marker of presynaptic terminals across six brain regions (entorhinal cortex, cerebellum, inferior temporal gyrus (Brodmann area 20/21, BA20/21), dorsolateral prefrontal cortex (BA46), primary visual cortex (BA17), and centrum semiovale (white matter, WM); **Fig. 1B, Extended data Fig. 1A**. Analysis of synapse density from array tomography images revealed strong correlations between SV2A and synaptophysin-positive synaptic puncta densities across grey matter regions and a weaker correlation in the white matter (centrum semiovale), where synapses were sparse (p<0.05 Spearman correlations for each grey matter region; **Fig. 1C** shows entorhinal cortex data; **Extended data Fig. 1B** shows all 6 regions). Mass spectrometry of brain homogenates prepared from entorhinal cortex of control subjects (n=24), individuals with early AD pathology (n=21), and those with late AD pathology (n=23) revealed a strong correlation between SV2A protein levels and synaptophysin peptide levels (**Fig. 1D**). In the same brain homogenate samples used for mass spectrometry, [³H]SynVesT-1 derived SV2A maximum binding sites (Bmax) also correlated with SV2A peptide (**Fig. 1E).** Bmax positively correlated with synaptophysin peptide levels and the levels of four distinct SV2A peptides in tissue homogenates (**Fig. 1F**).

**Figure 1:**
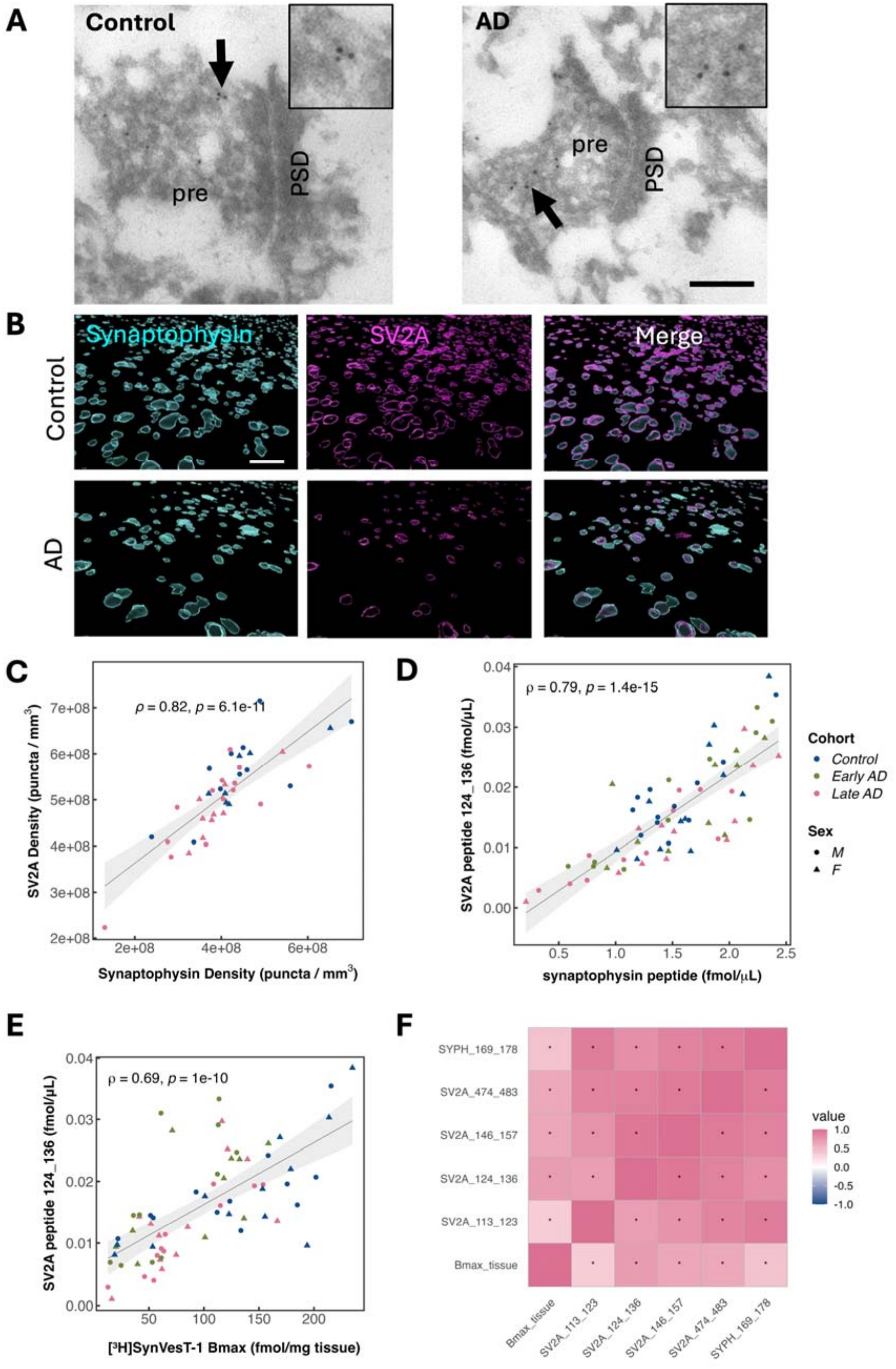
SV2A is present in presynaptic terminals in AD and control brain tissue. Representative images of immuno-electron microscopy staining for SV2A shows immunogold labelling specifically on presynaptic vesicles within presynaptic terminals (pre) opposed to a postsynaptic density (PSD). Arrows indicate gold particles, which are enlarged in insets (**A**; single AD and control case shown from n=11 per group imaged). Three-dimensional reconstructions of segmented array tomography staining revealed colocalization of synaptophysin (cyan) and SV2A protein (magenta) in synaptic puncta (**B**). Density of SV2A-positive synaptic puncta correlate strongly with density of synaptophysin-positive synaptic puncta (**C**). In tissue homogenates, mass spectrometry detection of SV2A peptide levels correlates with synaptophysin peptide levels (**D**) and with [^3^H]SynVesT-1 maximum radioligand binding (Bmax) levels (**E**). A matrix shows correlations between Bmax and mass spectrometry levels of 4 distinct SV2A and synaptophysin (SYPH) peptides (**F**; asterisks indicate significant correlations; numeric peptide identifiers are shown after protein abbreviations). All data in this figure are from the entorhinal cortex. Scale bars indicate 200 nm in A, 2 μm in B. Spearman’s correlation results with p-values are shown.

**Extended data Figure 1:**
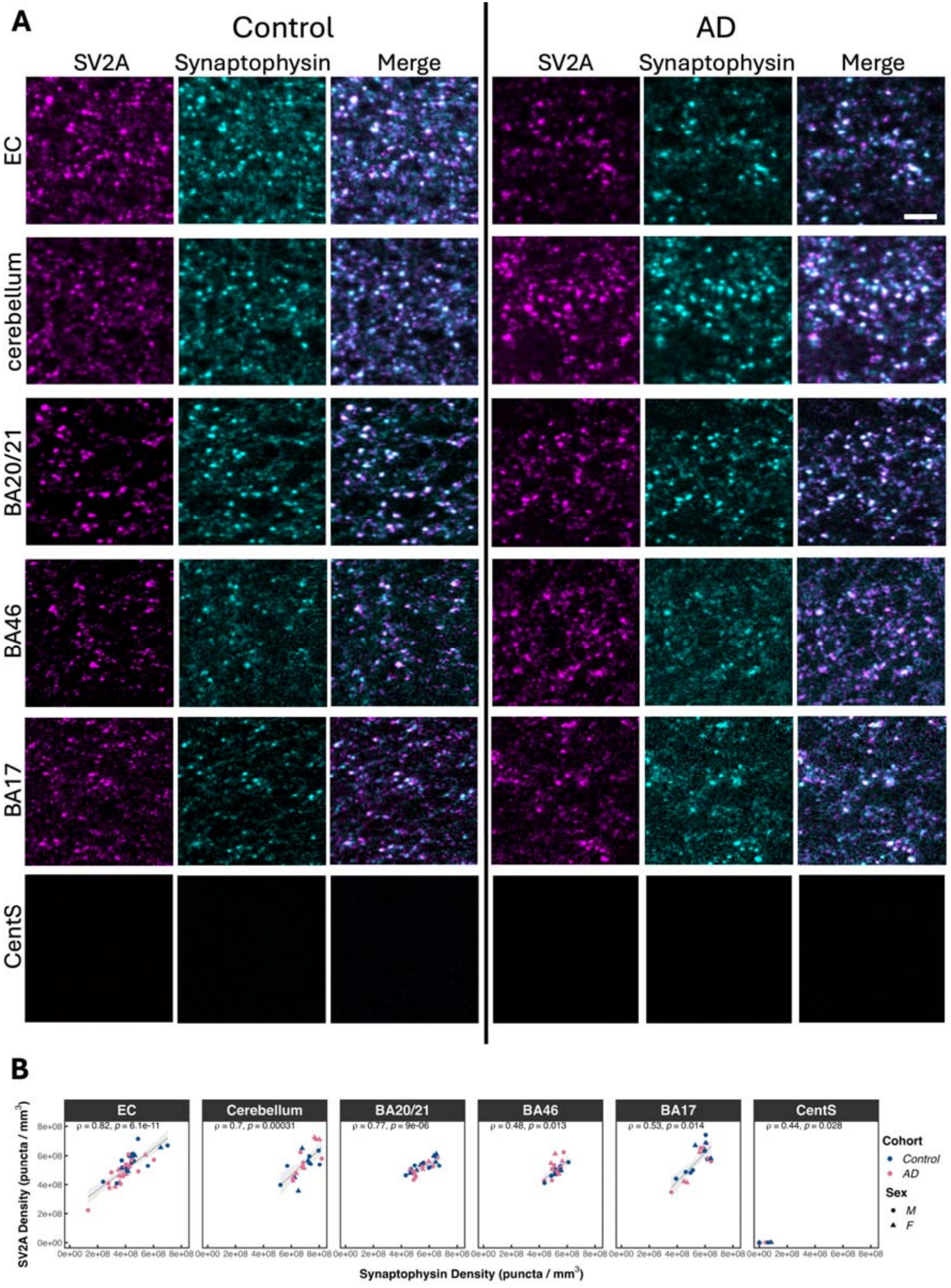
Examples of array tomography imaging from all brain regions examined. Representative micrographs are shown from single sections of array tomography image stacks across all six brain regions examined (**A**). Scale bar represents 5 μm. Quantification of synapse density (**B**) reveals positive correlations between SV2A-positive synapses and synaptophysin-positive synapses in all grey matter regions (Spearman’s correlations shown on graphs). EC: entorhinal cortex, BA: Brodmann area, CentS: centrum semiovale.

Comparing mass spectrometry data across brain regions revealed very low levels of SV2A peptides in the centrum semiovale, a white matter region with very few synapses (**Fig. 2A**). One of the four SV2A peptides measured (SV2A_124_136) had a 140-fold lower median level in the centrum semiovale, compared to both EC and cerebellum. In addition to SV2A and synaptophysin, we used mass spectrometry to measure peptides from 28 other proteins known to be present in synapses. In total the 42 peptides measured include 19 proteins found in pre-synapses (SV2A, synaptophysin (SYPH), synapsin 1 (SYN), Rab, Thy1, syntaxin (STX) A1, STXB1, STX7, synaptotagmin 1 (SYT1), vesicle-associated membrane protein 2 (VAMP2), chromogranin A (CHGA), phosphatidylethanolamine-binding protein (PEBP), VGF, secretogranin II (SCG2), synaptosomal-associated protein 25 (SNAP25), complexin (CPLX) 1, CPLX2, amphiphysin (AMPH), N-ethylmaleimide-sensitive factor, vesicle-fusing ATPase (NSF), dynamin 1 (DYN1), adaptor related protein complex 2 subunit beta 1 (AP2B1)); 5 proteins found in the synaptic cleft (contactin 2 (CNTN2), neuronal cell adhesion molecule 2 (NCAM2), neuronal pentraxins 1 and 2 (NPTX1, NPTX2), and NPTX receptor (NPTXR)), 2 proteins found in both pre and post-synapses (calmodulin (CALM1) and neuron specific potassium-chloride cotransporter (KCC2)); and one protein enriched in post-synapses (neurogranin (NEUG)). 27 of the 29 synaptic proteins measured were found at significantly lower levels in the centrum semiovale than in control EC (**Fig. 2B**). CNTN2 was higher in centrum semiovale, likely reflecting its enrichment in white matter and its role in synapses, and CALM1 was similar in the white matter region, also unsurprising since calmodulin is present in axons as well as synapses. In EC, 7 of the 29 synaptic proteins measured were lower in early AD and 17 were lower in late AD (**Fig. 2B**). In late AD, CHGA was higher in EC, which is interesting as this protein is found in large dense core vesicles of neurons and neuroendocrine cells where it has been implicated in alpha synuclein aggregation.^16^ In cerebellum, there are no differences in early AD in the 29 synaptic proteins measured and relatively few differences observed in late AD cerebellum compared to control subjects (**Fig. 2C**). In late AD cerebellum, 3 proteins were lower (SNAP25, SYT1, and CPLX2), and 3 were higher (STX7, PEBP, and CALM1). Exploratory analyses of relationships between SV2A radioligand binding (Bmax) in tissue homogenates and mass spectrometry levels of all 29 proteins measured showed significant correlations with a wide range of synaptic proteins in both the entorhinal cortex and cerebellum (**Fig. 2D** shows one peptide per protein analysed, **Extended Data Fig. 2** shows data from all peptides). Together, these high-resolution imaging, mass spectrometry, and radioligand binding data demonstrate that SV2A is a reliable marker of presynaptic terminals.

**Figure 2:**
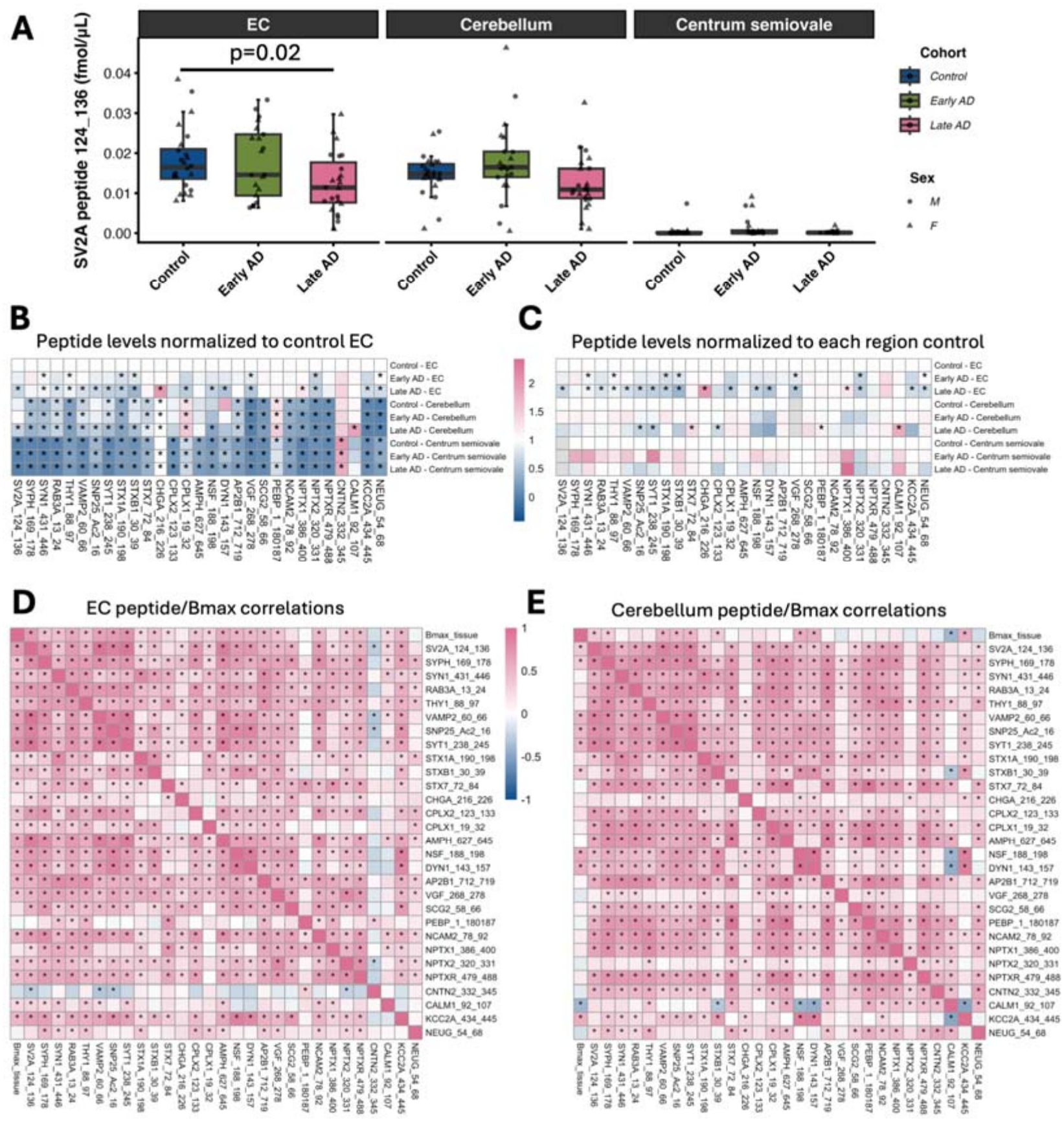
Synaptic protein loss in Alzheimer’s disease and correlation with SV2A radioligand binding. Mass spectrometry was used to quantify peptides from 29 proteins previously reported to be present in synapses in brain homogenates from control, early AD, and late AD tissue donors. Data for one of the four SV2A peptides measured is shown in panel **A** where a decrease in SV2A peptide levels was observed in entorhinal cortex (EC) of late AD compared to controls. In panel **B**, levels of each sample from all proteins were divided by the median of the entorhinal cortex (EC) samples from control cases to highlight any differences between brain regions. Pink colors indicate the median for each brain region is higher than control EC and blue indicate lower levels than control EC (**B**). In panel **C**, the same mass spectrometry dataset was normalized to the control data for each brain region separately (EC, cerebellum, and centrum semiovale) to detect disease-associated changes within each brain region. In EC, we generally observed lower levels of synaptic proteins in samples from early and late AD compared to control samples, while in cerebellum, there were overall less consistent changes between control and AD groups, and there were no significant differences in the centrum semiovale. When examining correlations between synaptic peptide levels and SV2A radioligand binding Bmax within the entorhinal cortex **(D)** and cerebellum **(E)**, the brain regions that contain most synapses, we observed strong positive correlations, indicating that radioligand binding to SV2A broadly correlates with synaptic protein levels. Asterisks represent significant post-hoc tests after a linear mixed-effects model ∼ Cohort * Region + Sex + PMI + (1|Case_ID) compared to control EC (**B**), significant post-hoc tests compared to control from each region (**C**), and exploratory uncorrected Spearman correlations (**D/E**).

**Extended data Figure 2:**
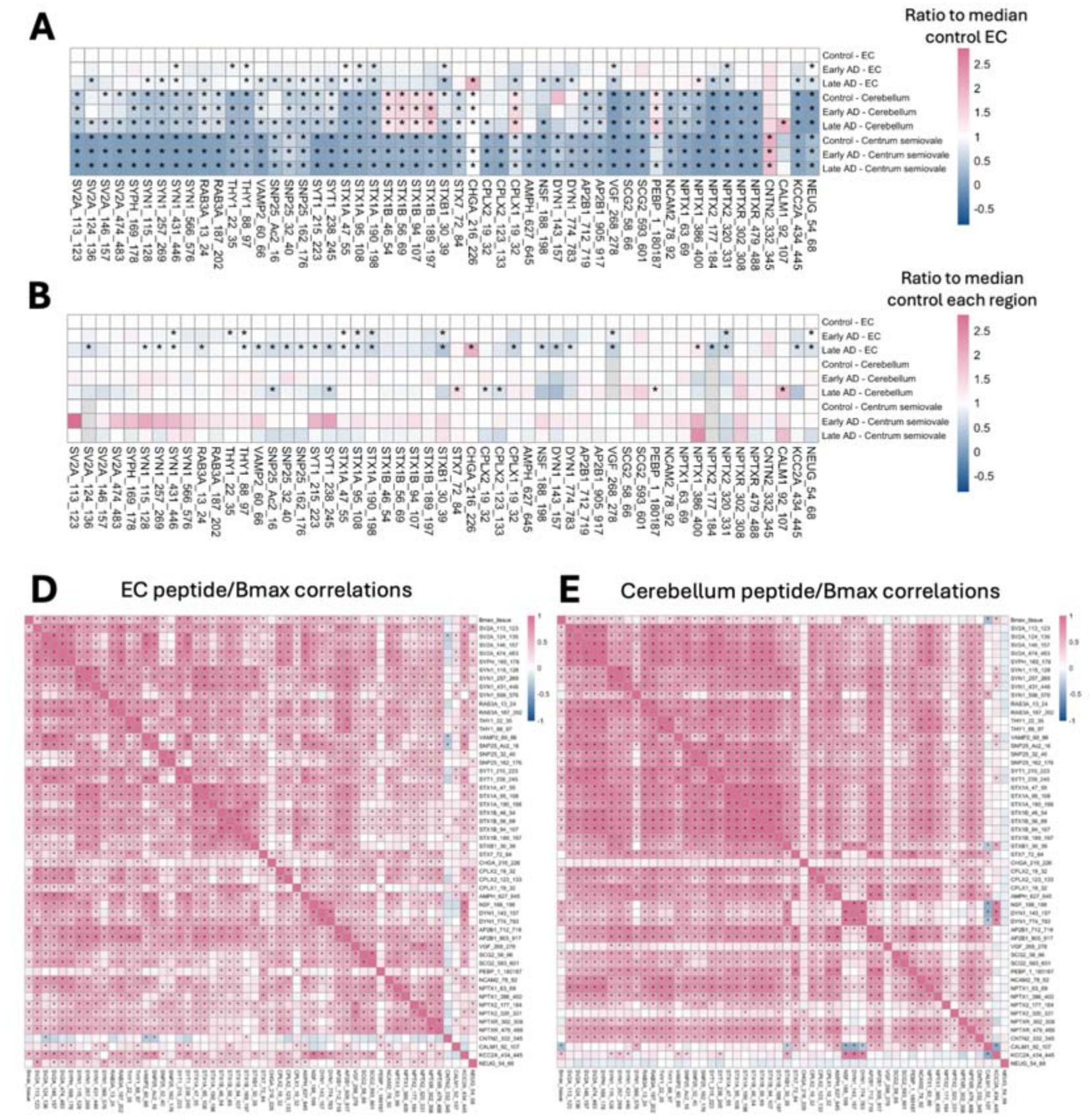
Mass spectrometry data with all peptides. In panel **A**, the levels of each sample across all 42 peptides were divided by the median of the entorhinal cortex (EC) samples from control cases to highlight differences between brain regions. Pink colours indicate that the median for each brain region is higher than that of control EC, and blue indicates lower levels than control EC (**A**). In panel **B**, the same mass spectrometry dataset was normalised to the control data for each brain region (EC, cerebellum, and centrum semiovale) to detect disease-associated changes within each region. In EC, we generally observed lower synaptic protein levels in samples from early and late AD compared to control samples, whereas in the cerebellum, changes were less consistent between control and AD groups, and there were no significant differences in the centrum semiovale. When examining correlations between synaptic peptide levels and SV2A radioligand binding Bmax in the entorhinal cortex and cerebellum (the brain regions that contain most synapses; **C, D**), we observed strong positive correlations, indicating that radioligand binding to SV2A broadly correlates with synaptic protein levels. Asterisks represent significant post-hoc tests after a linear mixed effects model ∼ Cohort * Region + Sex + PMI + (1|Case_ID) compared to control EC (**A**), significant post-hoc tests compared to control from each region (**B**), and exploratory uncorrected Spearman correlations (**C, D**).

After confirming that SV2A immunostaining accurately labels presynaptic terminals, we set out to measure synapse loss in AD by quantifying SV2A-positive synapses. Array tomography synapse density data were analysed using a linear mixed-effects model (density ∼ cohort * region + PMI + Sex + (1|Case)). We observed regional differences in synapse density (**Fig. 3A/B;** ANOVA after a linear mixed-effects model, effect of region, df=5, F=133.47, p<0.0001) and an interaction between region and disease cohort (interaction, df=5, F=10.02, p<0.0001). Post-hoc Tukey-corrected tests revealed lower SV2A-positive synapse density in the entorhinal cortex of AD cases (effect size 0.81, df=77.2, t=3.64, p=0.0005), and higher synapse density in the AD cerebellum (effect size –0.50, df=73.4, t=-3.21, p=0.002). There were no significant differences in SV2A-positive synapse density in the centrum semiovale (effect size –0.21, df=437.8, t=-0.43, p=0.67). Maximum binding (Bmax) of [^3^H]SynVesT-1 radioligand in brain homogenates from entorhinal cortex and cerebellum differed by disease status (ANOVA after linear mixed effects model, df=2, F=6.32, p=0.002) and by brain region (df=1, F=13.54, p=0.003). Bmax could not be reliably measured in white matter, likely due to very low synaptic protein levels, as seen in Fig 2. Post hoc testing revealed a significant loss of maximal radioligand binding in late-stage AD cases compared to controls in the entorhinal cortex (**Fig. 3C**; Tukey corrected test df=128, t=3.64, p=0.001). The radioligand dissociation constant (*K*_d_, nM) did not differ between groups or brain regions (Mean Kd: EC, Control = 5.65, E-AD = 4.22, L-AD = 6.87; CB, Control = 7.90, E-AD = 16.15, L-AD = 8.23) (ANOVA after linear model ∼ Cohort * region + Sex + PMI: effect of Cohort df=2, F=0.58, p=0.56; effect of brain region df=1, F=2.06, p=0.15).

**Figure 3:**
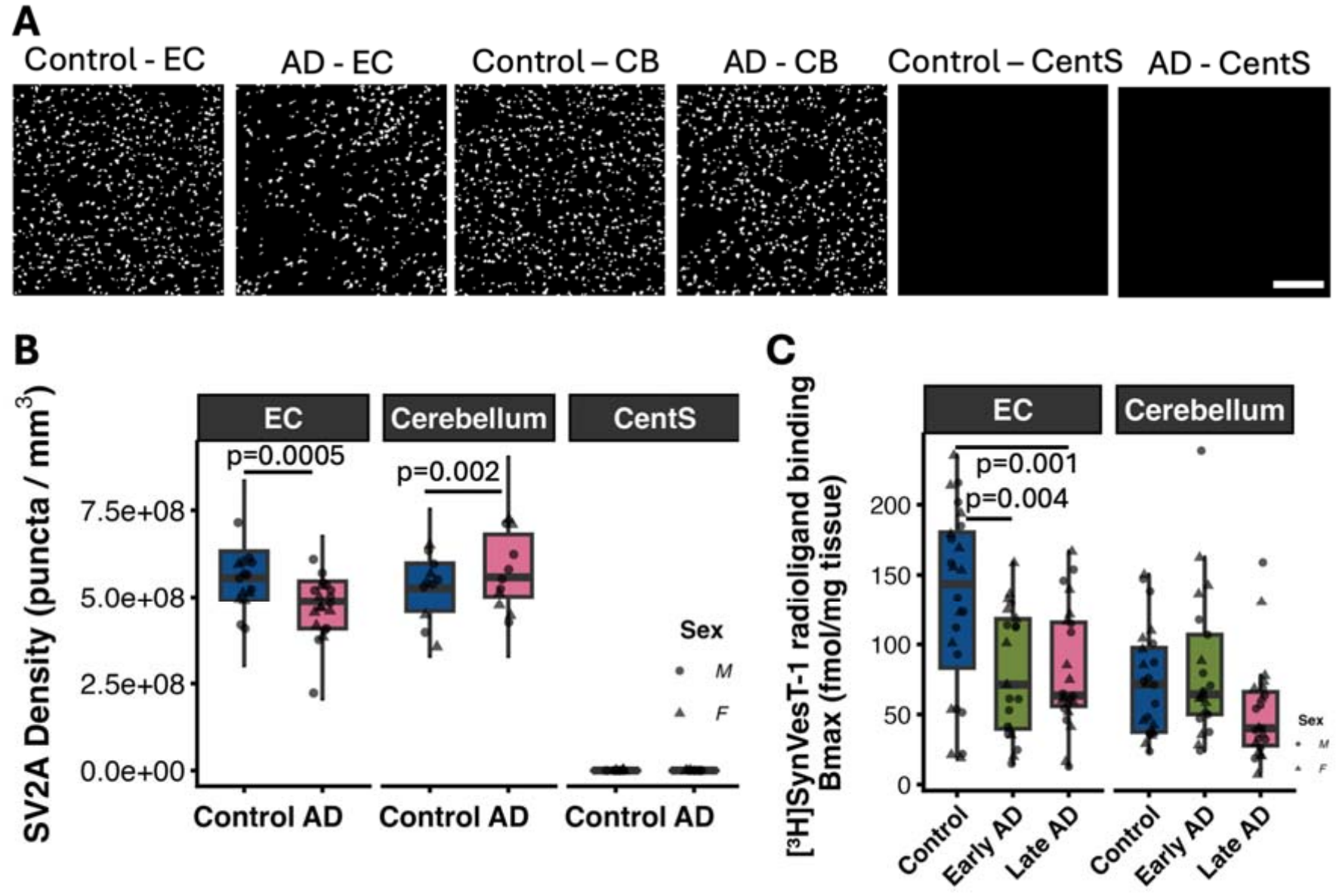
SV2A-positive synapse density loss in the entorhinal cortex of AD brain paralleled by loss of SV2A radioligand binding. Segmented SV2A array tomography staining (**A**) was used to measure SV2A-positive synapse density. Density varies by region, with significant loss of synapses in the entorhinal cortex in AD compared to control and a significant increase in synapse density in the cerebellum (**B**). The maximum binding with the SV2A-targeted [^3^H]SynVesT-1 radioligand is decreased in late AD brain tissue homogenate in the entorhinal cortex and unchanged in the cerebellum (**C**). P-values are shown from Tukey-corrected post-hoc tests after linear mixed-effects models (∼ cohort * region + PMI + Sex + (1|Case)). Scale bar represents 10 μm.

To assess whether there is loss of SV2A protein levels in remaining synapses in AD, we examined post-mortem tissue using complementary modalities. SV2A intensity within synaptic puncta quantified by array tomography served as a proxy for synaptic SV2A protein. The intensity of SV2A staining was normalised to the intensity of a sample prepared from the same control case, cut, stained, and imaged fresh for each imaging session, to control for variability in staining and detector drift (**Fig. 4A**). The intensity of SV2A staining in individual synapses did not differ between cohorts or brain regions (**Fig. 4B**, ANOVA after linear mixed effects model on Tukey-transformed data ∼ Cohort * Region + Sex + PMI + 1|Case, p>0.05 for Cohort and Region), but there was an interaction between diagnosis (cohort) and region (df=218, F=5.36, *p*=0.021). Post hoc tests showed no differences between control and AD in the entorhinal cortex or cerebellum. Quantification of the number of gold particles detected with immuno-electron microscopy (n=11 AD, 11 control) revealed no difference in the SV2A immunogold labelling between AD and control in the entorhinal cortex (**Fig. 4C**, ANOVA after linear mixed effects model on Tukey-transformed data ∼ Cohort + Sex + 1|Case; effect of cohort F[1,19]=0.75, *p*=0.40). [^3^H]SynVesT-1 binding in synaptic-enriched synaptoneurosome fractions from entorhinal cortex and cerebellum showed no significant differences between groups in SV2A radioligand binding to protein in remaining synapses (**Fig. 4D**). Luminex-based immunoprofiling demonstrated AD-associated changes, including decreased total tau in entorhinal cortex homogenates in AD, likely reflecting neuronal loss, and increases in the ratio of tau phosphorylated at residue 231 to total tau in this region, likely reflecting accumulation of tau pathology (**Extended Data Fig. 3**). We also observed loss of total tau in remaining synapses in the synaptic fraction in both early and late AD (**Extended Data Fig. 3**).

**Figure 4:**
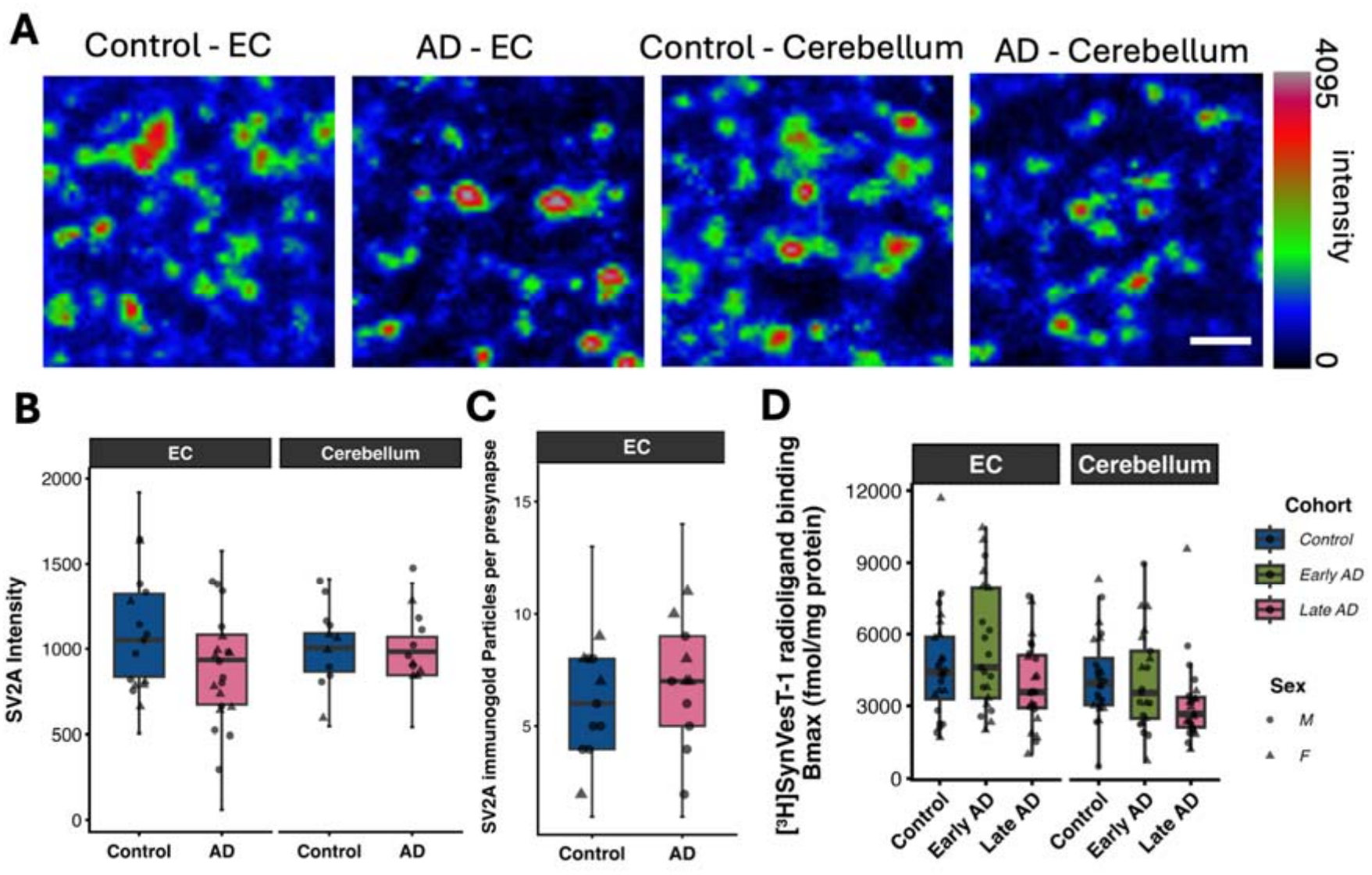
SV2A protein levels in remaining synapses are not substantially changed in AD. Fluorescence intensity in SV2A-positive puncta (**A**) was measured using array tomography. Quantification of intensity (**B**) shows no significant change in the AD entorhinal cortex, the brain region with synapse loss, or in the cerebellum. Quantification of immunogold labelling of SV2A by electron microscopy in the entorhinal cortex similarly shows no loss of SV2A in the remaining synapses (**C**). Radioligand binding with [^3^H]SynVesT-1 is also unchanged in synaptic-enriched fractions (**D**). Scale bar represents 2 μm.

**Extended data Figure 3:**
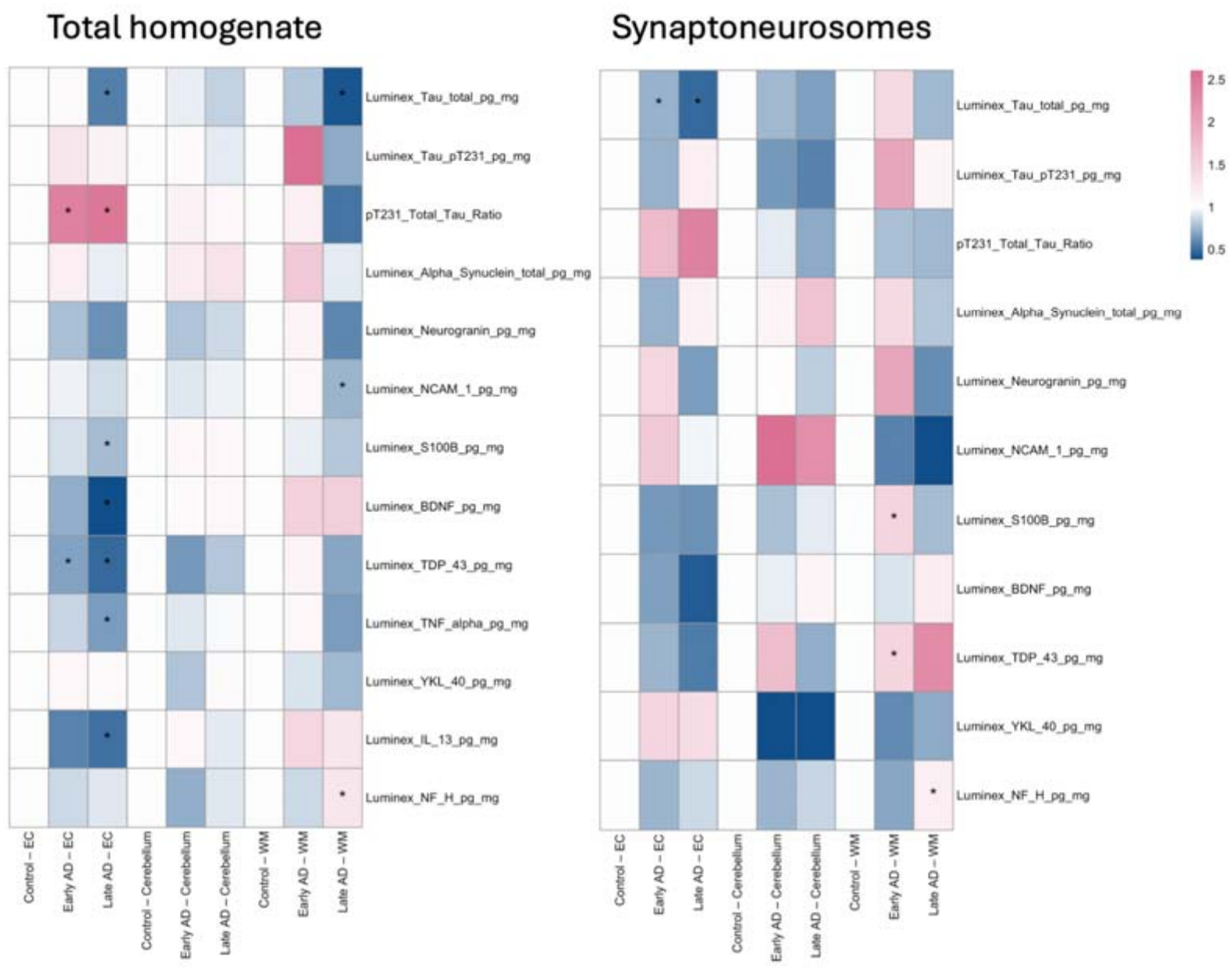
Multiplex immunoassay of brain homogenates and synapse-enriched synaptoneurosome fractions. Luminex profiling normalised to control for each brain region showed multiple protein changes in AD in total homogenates. Asterisks indicate Holm corrected p value < 0.05 after linear mixed effects model within each fraction (analyte ∼ Cohort * Region + Sex + (1 | Case_ID) + (1 | Tissue_Source) + (1 | Plate)). Only analytes detected in more than 90% of samples were included in the analysis.

Combined results from high-resolution synapse imaging, radioligand binding, and molecular analyses across multiple brain regions provided novel, multilayered evidence that SV2A PET signal reductions in AD reflect synapse loss rather than decreased protein levels within remaining synapses. To begin to directly examine whether variation in SV2A PET signal reflects differences in synapse density, post-mortem tissue from the EC and centrum semiovale was examined from six participants who had completed [¹ F]SynVesT-1 PET within 27 months prior to death (SV2A PET years to autopsy; Mean±SD: 1.675±0.53) **Fig. 5A** shows PET images from 5 of these participants (one participant, Case ID = FNIH04, was excluded from PET analysis due to large movement artefacts). Three of these cases with both PET and post-mortem tissue donation had a diagnosis of dementia due to AD (Thal: 5; Braak: V/VI), one had mild cognitive impairment and primary age-related tauopathy (PART) (Thal: 0; Braak IV) and two were cognitively normal controls with intermediate AD neuropathological changes (Thal: 3; Braak IV). SV2A-positive synapse density measured by high-resolution array tomography in these *in vivo* with post-mortem cases was compared with that of the broader post-mortem cohort in the same regions (**Fig. 5B**), with all six cases falling within the range observed in the broader cohort respective to AD diagnosis.

**Figure 5:**
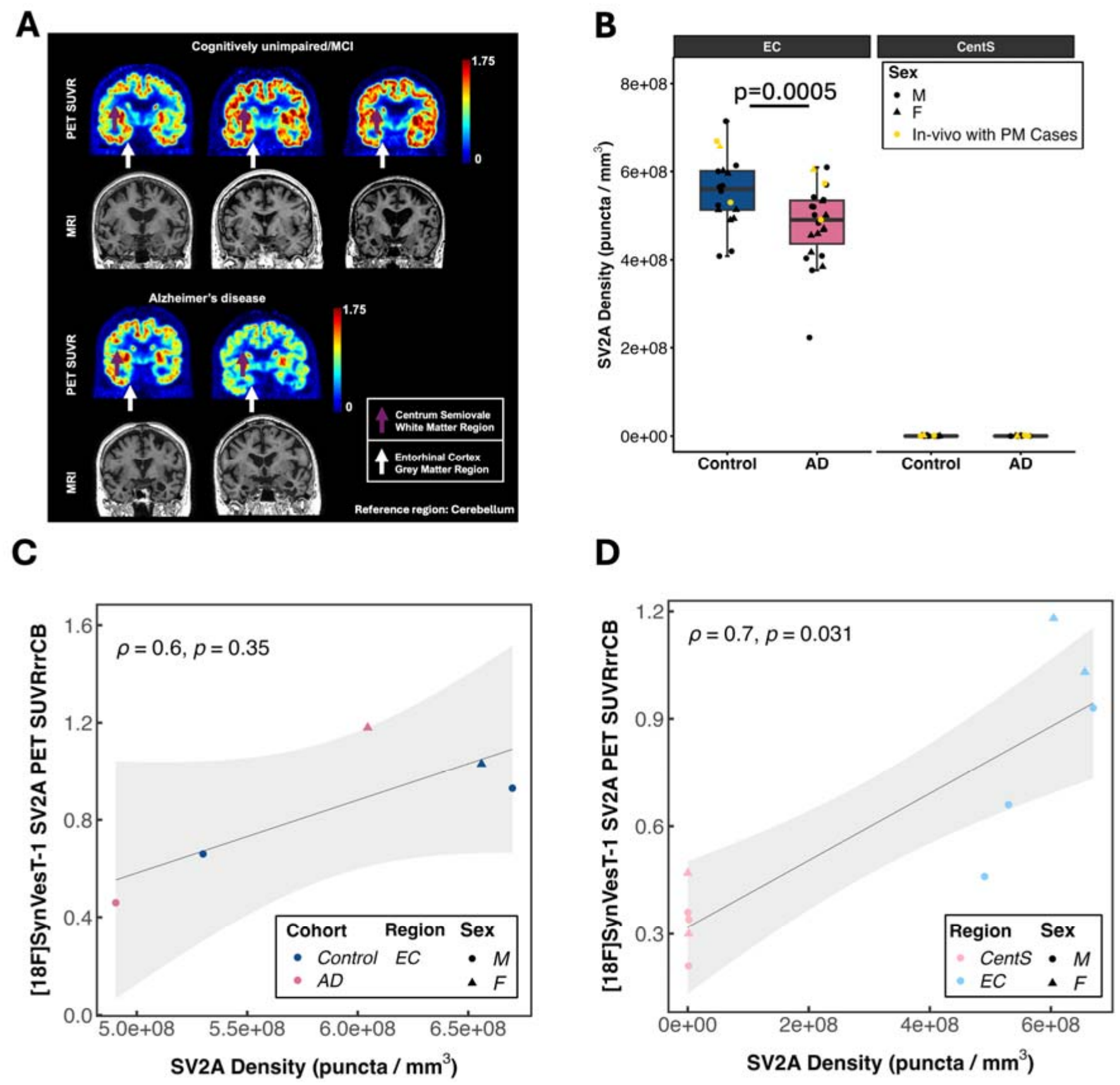
*In vivo* – post-mortem comparison of [¹F]SynVesT-1 PET imaging and SV2A positive synapse density in the entorhinal cortex and centrum semiovale in five cases. (A) *In vivo* [¹ F]SynVesT-1 PET images, shown as mean SUVR parametric maps (whole-cerebellum referenced). Coronal slices are shown for five participants: two cognitively unimpaired and one mild cognitive impairment (MCI) case (top row) and two Alzheimer’s disease (AD) cases (bottom row), each with corresponding MRI. White arrows indicate the entorhinal cortex; purple arrows indicate a representative white matter area for the centrum semiovale. **(B)** Post-mortem SV2A-positive synapse density in the entorhinal cortex (EC) and centrum semiovale (CentS) in Control and AD cases. Individual points represent case-level median SV2A density (puncta/mm^3^); point shape indicates sex, with *in vivo* with post-mortem cases highlighted in gold. **(C–D)** Association between post-mortem SV2A-positive synapse density and *in vivo* [¹ F]SynVesT-1 PET cerebellum-referenced standardised uptake value ratio (SUVRrrCB) in the EC **(C)** and EC plus CentS **(D)**. Point shape indicates sex and, in **(D)**, colour indicates region. Lines show linear regression fits with 95% confidence intervals; Spearman’s ρ and corresponding P values are shown.

Consistent with the post-mortem cohort, SV2A-positive synapse density differed markedly between EC and centrum semiovale (**Fig. 5B**). In EC, SV2A-positive synapse density was 13.8% lower in AD than in controls (effect size = 0.81, SE = 0.22, df = 73.4, *p* = 0.0005), whereas SV2A-positive synapse density was markedly lower in centrum semiovale in both groups. A corresponding regional difference was apparent in five participants, with lower [¹ F]SynVesT-1 PET tracer signal in the centrum semiovale than in the EC grey matter region (**Fig. 5A**).

In line with this regional concordance, across the five *in vivo* with post-mortem cases, EC SV2A-positive synapse density was positively associated with [¹ F]SynVesT-1 PET standardized uptake value ratio normalized to whole cerebellum, although the correlation did not reach significance (SUVR; Spearman’s ρ = 0.6, *p* = 0.35; **Fig. 5C**). When EC and centrum semiovale measurements were analysed together, a similar positive association was observed between post-mortem SV2A-positive synapse density and *in vivo* PET SUVR (ρ = 0.7, *p* = 0.031; **Fig. 5D**). Similar correlations were observed with SUV and with SUVR using a white matter reference region (**Extended Data Fig. 4**). Although the *in vivo*-post-mortem study includes a relatively small number of cases, these findings provide evidence that regional variation in [¹ F]SynVesT-1 PET signal reflects underlying differences in SV2A-positive synapse density.

**Extended Data Figure 4:**
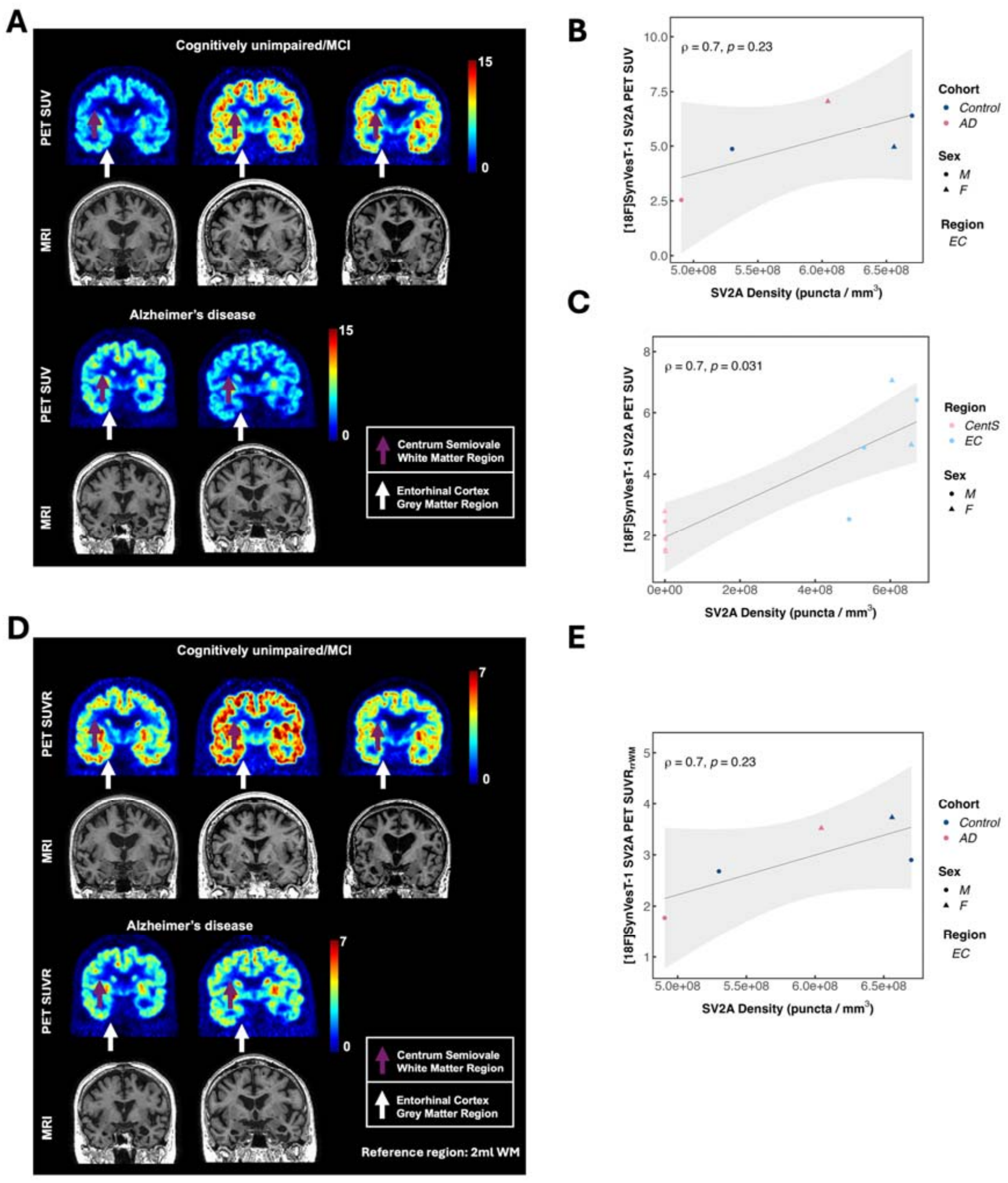
Preliminary concordance between *in vivo* [¹ F]SynVesT-1 PET and post-mortem SV2A-positive synapse density in the entorhinal cortex and centrum semiovale, using SUV and white-matter-referenced SUVR. (**A, D**) *In vivo* [¹ F]SynVesT-1 PET images, shown as **(A)** SUV and **(D)** 2 mL WM-referenced SUVR parametric maps. Coronal slices are shown for five participants: two cognitively unimpaired and one mild cognitive impairment (MCI) case (top row) and two Alzheimer’s disease (AD) cases (bottom row). White arrows indicate the entorhinal cortex; purple arrows indicate a representative white matter area for the centrum semiovale. **(B, C)** Spearman correlations between post-mortem SV2A-positive synapse density (puncta/mm³) and SUV in the entorhinal cortex **(B)** and across entorhinal cortex and centrum semiovale **(C)**. **(E)** Spearman correlation between post-mortem SV2A-positive synapse density and 2 mL white matter-referenced SUVR (SUVRrrWM) in the entorhinal cortex. Point shape indicates sex and, in **(C)**, colour indicates region. Lines show linear regression fits with 95% confidence intervals; Spearman’s ρ and corresponding P values are shown. These analyses complement the main figure (Figure 5), in which PET signal is expressed as cerebellum-referenced SUVR (SUVRrrCB).

## Discussion

Our data show that SV2A-positive synapses are reduced in the entorhinal cortex in AD. SV2A and synaptophysin, a widely used and well-validated presynaptic marker, show strong correlations in both synapse density measured with array tomography and protein levels measured by quantitative mass spectrometry. SV2A radioligand binding using [^3^H]SynVesT-1 is similarly decreased in entorhinal cortex homogenates from AD cases, paralleling synapse loss and correlating with SV2A and multiple other synaptic proteins. In contrast, analyses of remaining synapses reveal no reduction in SV2A protein or radioligand binding, indicating that lower SV2A PET signal reflects true synapse loss rather than decreased SV2A content within surviving synapses.

In our post-mortem data, we observed strong correlations between densities of SV2A-positive synapses and synaptophysin-positive synapses. Prior studies have examined SV2A colocalization or correlation with other synaptic proteins in post-mortem tissue using confocal or widefield imaging of standard histological tissue sections. Two studies report significant but comparatively weak correlations between SV2A and synaptophysin staining in human brain tissue,^14,17^ and one small study notes colocalization of SV2A with postsynaptic markers in addition to synaptophysin.^18^ These discrepancies likely reflect the lower spatial resolution of earlier imaging approaches.

Here, we used array tomography to overcome the axial resolution limits of light microscopy, enabling more reliable quantification of synapse density and protein colocalization.^19,20^ In addition, multimodal radioligand binding and mass-spectrometry assays demonstrated robust correlations between SV2A and a wide range of synaptic proteins. Finally, immuno-electron microscopy confirmed that the antibodies used for SV2A and synaptophysin specifically label presynaptic vesicles, validating the molecular specificity of our measurements.^21^

Three previous studies of post-mortem tissue support our conclusion that SV2A-positive synapses are lost in neurodegenerative diseases. Frigero and colleagues reported similar patterns of synaptophysin and SV2A synapse loss across 8 brain regions in Parkinson’s disease (n=12), dementia with Lewy bodies (n=6), and Parkinson’s disease with dementia (n=9) compared to controls (n=20). Bavarsad et al. similarly observed reduced SV2A staining intensity across 6 brain regions in early-onset AD (n=6), late-onset AD (n=6), progressive supranuclear palsy (n=6), and frontotemporal dementia with TDP-43 inclusions (n=6) compared to controls (n=7).^14^ Our data extend these findings with higher resolution images, including both immunogold electron microscopy showing SV2A labelling of presynaptic vesicles and array tomography demonstrating direct colocalization of SV2A and synaptophysin. Kumar and colleagues reported lower SV2A radioligand binding (with UCB-J) in brain homogenates from the hippocampus of AD patients compared to control^15^, consistent with our observation of decreased binding in entorhinal cortex homogenates. However, they also observed reduced radioligand binding in a small cohort of synaptic-enriched fractions from the hippocampus (n=2 per group). These differences may reflect variation in synaptic preparation methods, brain regions, or radioligands used. Our study offers several advantages, including a larger sample size (n=21-24 per group), direct measurement of SV2A-positive synapse density and observation of correlations among synapse densities, SV2A radioligand binding and mass spectrometry measures of SV2A and other synaptic proteins, that strengthen the argument that SV2A is a reliable marker of synapse loss in disease. Our data and previous studies support the utility of SV2A measures as useful for tracking synapse loss in many neurodegenerative diseases. This idea is supported by prior PET studies using SV2A tracers that report loss of SV2A PET signal across several neurodegenerative diseases. including AD,^7–9,22^ frontotemporal dementia,^23^ and primary tauopathies.^24,25^ In Parkinson’s disease, SV2A reductions have been detected, including in the substantia nigra, however, tracers like vesicular monoamine transporter type 2 (VMAT2) may show higher sensitivity for monitoring synapse degeneration in monoaminergic diseases.^26,27^ In AD, reductions in global SV2A PET signal were associated with higher levels of several synaptic proteins in CSF,^28^ further strengthening the argument that SV2A PET signal loss reflects loss of synapses. Here, we were able to extend these data by directly comparing regional radioligand binding, synaptic protein levels in brain, and synapse densities.

In our post-mortem analyses, we observed clear regional differences in SV2A-positive synapse density. Frigero and colleagues similarly reported some regional variation in SV2A-positive synapses in control cases.^17^ They did not examine all the same brain regions as in our current work, but in controls they observed a significantly lower SV2A synapse density in the medial temporal gyrus (BA21) than in the fusiform gyrus (on the ventral surface between the temporal and occipital lobes). Bavarsad et al. found relatively consistent SV2A staining intensity across 6 brain regions^12–14^; however, their imaging was at much lower resolution (20x magnification), and they did not directly analyse synapse density but rather the intensity of synaptic staining labeled with a chromogen. We observed a higher density in the control BA20/21 than in the dorsolateral prefrontal cortex (BA46) or the occipital cortex (BA17). Rigorous stereological determinations of synapse density using electron microscopy in 5 control tissue donors similarly showed lower occipital and frontal cortex synapse density than temporal cortex synapse density, in agreement with our array tomography results.^29^ Based on Figure 5C/D, we observed a 67% reduction in PET signal in white matter compared to the entorhinal cortex, which corresponds to 100% fewer puncta measured by array tomography. We interpret the residual signal in PET as non-specific tracer binding. Synapse density measurements in the entorhinal cortex show a 26% difference from the highest density to the lowest via array tomography, compared to a 54% difference when measured using PET. This discrepancy between modalities is likely caused by the grey matter volume loss in AD, which reduces the PET signal due to the partial volume effect.^30^

Several previous PET studies using SV2A tracers have used the cerebellum as a reference region to calculate standardised uptake value ratio (SUVR) and no between-group difference has been found in cerebellar binding^7,22,31–33^. Our data show a slight increase in SV2A-positive synapse density in the cerebellum in AD, suggesting that it may not be an optimal reference region for SV2A PET studies in AD, as differences between AD and controls detected using cerebellar-normalised SV2A PET could, in part, reflect increased cerebellar synapse density rather than decreased density in other regions. However, the array tomography measurements were restricted to the synapse-rich molecular layer of the cerebellar cortex. PET lacks the spatial resolution to isolate cerebellar grey matter; thus, cerebellar PET signal is influenced by adjacent layers and interspersed white matter, which contains few synapses, leading to an underestimation of molecular layer synapse density. Our data from homogenized tissue from cerebellum does not show increases in SV2A protein levels or radioligand binding. As these homogenates are from tissue volumes similar to the resolution of PET voxels and contain both neuropil and intercalating white matter tracts, these homogenate measures reflect a better comparison to the PET data than synapse density in neuropil layers of cerebellum. Since neocortex has more uniform grey matter for volumes larger than PET voxels, the measurement of SV2A PET likely more accurately reflects synapse density.

These observations prompted us to consider the white matter as an alternative reference region for SV2A PET. Both PET and array tomography demonstrated substantially lower SV2A signal in the centrum semiovale than in grey matter, consistent with the relative paucity of synapses in this region. Importantly, centrum semiovale SV2A-positive synapse density remained minimal and showed no evidence of disease-related change across AD and control cases, suggesting that synaptic density here is relatively stable—a desirable characteristic of a reference region. Compared with the cerebellum, the centrum semiovale may therefore provide a more homogeneous region that is potentially less susceptible to anatomical and disease-related confounds. In the present study, however, we retained cerebellum-referenced SUVR as our primary outcome measure, as this is the primary *in vivo* methodology for quantification of SV2A-PET in AD. Also, there was minimal difference in its correlation with post-mortem array tomography data compared with non-referenced SUV or 2 mL white-matter-referenced SUVR (Extended Data Figure 4). We note that the non-specific centrum semiovale signal showed some variability across cases, similar to previous observations by Mecca et al ^7^, and a definitive evaluation of the optimal reference region for SV2A PET will require a larger cohort.

We have previously observed synapse loss around plaques and an association between accumulation of pathological tau and synapse loss in post-mortem AD tissue^34–37^. In the current study, we observed reduction in total tau levels in remaining synapses in both early and late AD using a multiplex immuno-assay on synaptic enriched fractions. Loss of the physiological functions of tau in synapses could contribute to synaptic and cognitive dysfunction as has been observed in mice with conditional knockout of tau in adulthood^38,39^. Several recent PET imaging studies combining tracers that relate tau pathology with SV2A imaging showed lower SV2A binding in regions with tau pathology in people with cognitive impairment or AD^22,31–33^. Amyloid PET positivity was also associated with lower synapse density in the entorhinal cortex and hippocampus^22^. Future studies should examine the synaptic accumulation of pathological proteins in tissue from people who underwent SV2A PET imaging during life.

Several limitations of this study should be acknowledged. First, the number of cases with matched ante-mortem PET imaging and post-mortem synapse quantification was limited (n=5), reducing statistical power. Although the within-EC correlation between [¹ F]SynVesT-1 PET signal and SV2A-positive synapse density did not reach statistical significance, combining the entorhinal cortex (EC) and centrum semiovale yielded a significant correlation, supporting the interpretation that *in vivo* SV2A PET measurements reflect underlying synaptic density. The strongest evidence comes from the marked distinction between the entorhinal cortex and centrum semiovale, which was consistently observed across both PET and post-mortem measures. These findings should be considered preliminary and will be strengthened by future evaluation of a larger cohort. In particular, studies incorporating a greater number of grey matter regions will be essential to establish whether the relationship holds for more subtle regional differences within individuals, and whether Alzheimer’s disease–associated reductions relative to controls can be reliably detected with comparable sensitivity across both modalities.

A further limitation is the interval between PET imaging and death. Although the study aimed to acquire scans within 24 months of death, the unpredictable timing of death resulted in unavoidable variability in the imaging-to-autopsy interval. Because synaptic density is dynamic—changing through both neurodegenerative processes and normal plasticity— changes occurring between PET acquisition and tissue collection represent an additional source of biological variability that may obscure direct *in vivo* to post-mortem comparisons, particularly for subtle within-individual regional differences. One distinct strength, however, is that the post-mortem interval (PMI) for the *in vivo* with post-mortem cases was <5 hours (Methods; Table 1), which preserved synaptic structure for analysis.

**Table 1:**
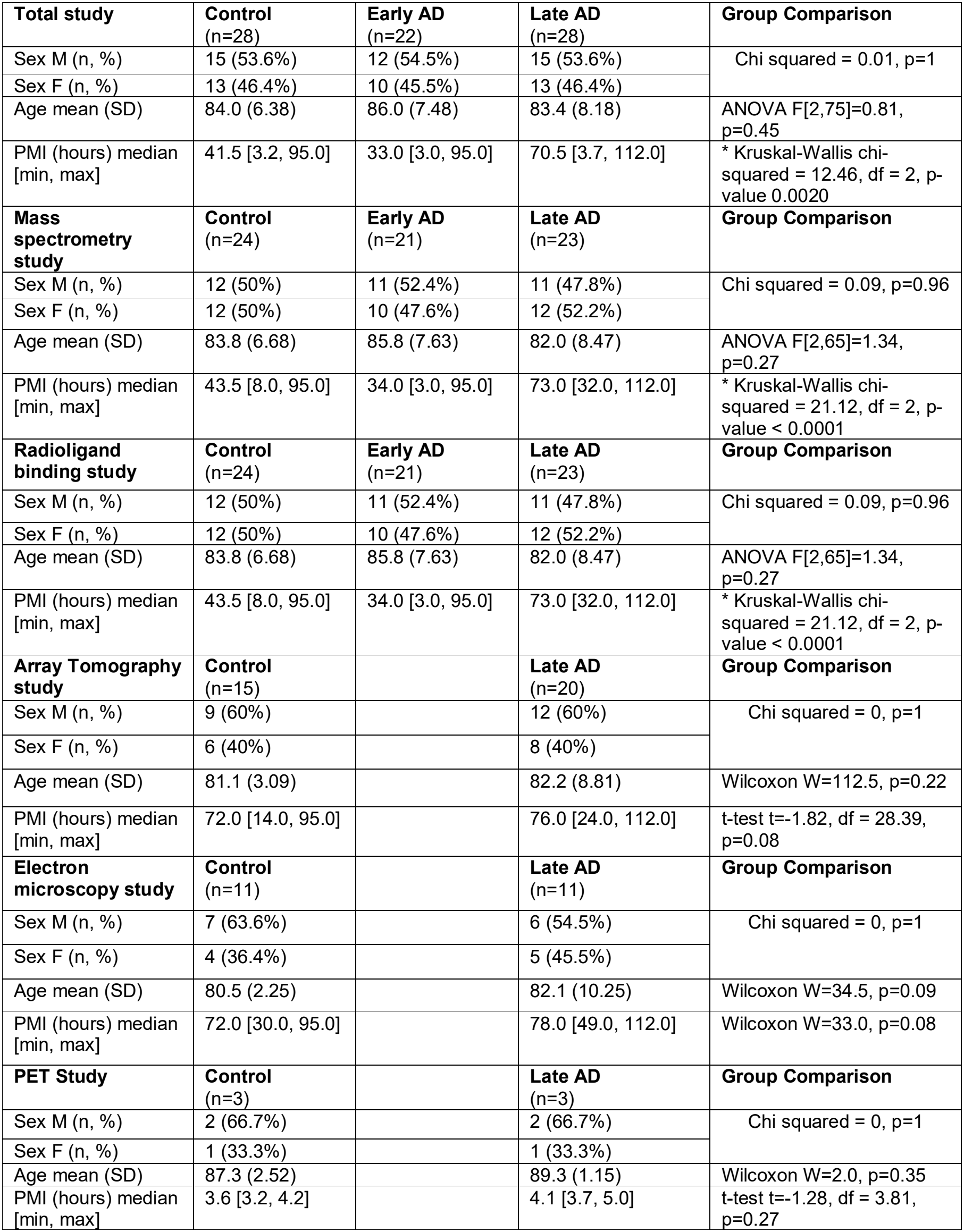
Demographic summary data of brain tissue donors. SD – standard deviation, PMI – post-mortem interval, AD – Alzheimer’s disease.

Nevertheless, the convergence of *in vivo* SV2A PET imaging, high-resolution synapse quantification, and molecular analyses provides important proof of concept that the SV2A PET signal reflects underlying synaptic density in the human brain. By demonstrating that reductions in SV2A PET signal are associated with synapse loss rather than reduced SV2A expression within remaining synapses, these findings strengthen the biological interpretation of SV2A PET as a measure of synaptic loss in AD.

Together, these findings support SV2A PET as a reliable marker of synapse density. This approach offers a promising tool for assessing whether therapeutic interventions can slow or prevent synapse loss in AD and other neurodegenerative conditions.

## Methods

### Subjects

Use of human tissue for post-mortem studies has been reviewed and approved by the Edinburgh Brain Bank ethics committee and the Academic and Clinical Central Office for Research and Development Medical Research Ethics Committee, a joint office of the University of Edinburgh and NHS Lothian (approval 15-HV-016). The Edinburgh Brain Bank is a Medical Research Council-funded facility with research ethics committee approval (11/ES/0022). Subjects included in the postmortem comparison of [¹ F]SynVesT-1 PET imaging and SV2A-positive synaptic density were participants in the Arizona Study of Ageing and Neurodegenerative Disorders (AZSAND), a longitudinal clinicopathological study of normal ageing, cognition, and movement disorders in older adults that has been conducted in Sun City, Arizona, since 1996^40^. Autopsies were performed through the Banner Sun Health Research Institute Brain and Body Donation Program (BBDP, www.brainandbodydonationprogram.org). All participants provided Institutional Review Board (IRB)-approved informed consent for longitudinal clinical assessments during life and for brain and/or body donation after death (WCG Institutional Review Board Study Number 1132516; approved August 5, 2022). Participants underwent annual standardised neurological, cognitive, and movement disorder evaluations. Neuropathological assessments were performed using standardised AZSAND protocols and included comprehensive examination of multiple brain regions with histological and immunohistochemical staining for Alzheimer’s disease and related neurodegenerative pathologies. Alzheimer’s disease neuropathologic change was classified according to NIA-AA criteria based on neuritic plaque burden and Braak neurofibrillary tangle stage. Table 1 shows summary demographic data for each part of the study. Inclusion and exclusion criteria for each group is as follows: Controls – no neurological or psychiatric clinical diagnoses and limited neuropathological changes at autopsy (tau Braak 0-II), Early Alzheimer’s disease (Early AD) related changes (tau Braak III-IV with amyloid pathology present and limited non-AD pathologies); Late Alzheimer’s (Late AD) – clinical dementia diagnosis and confirmed neuropathological diagnosis of AD with Braak stage V or VI, limited non-AD pathologies. For AT experiments, Early AD cases with no clinical diagnoses of cognitive impairment were included as controls; however, for MS and RB experiments, controls, Early AD, and Late AD cases were separated out due to higher-throughput methods. See **extended data table 1** for all case details.

**Extended data table 1:**
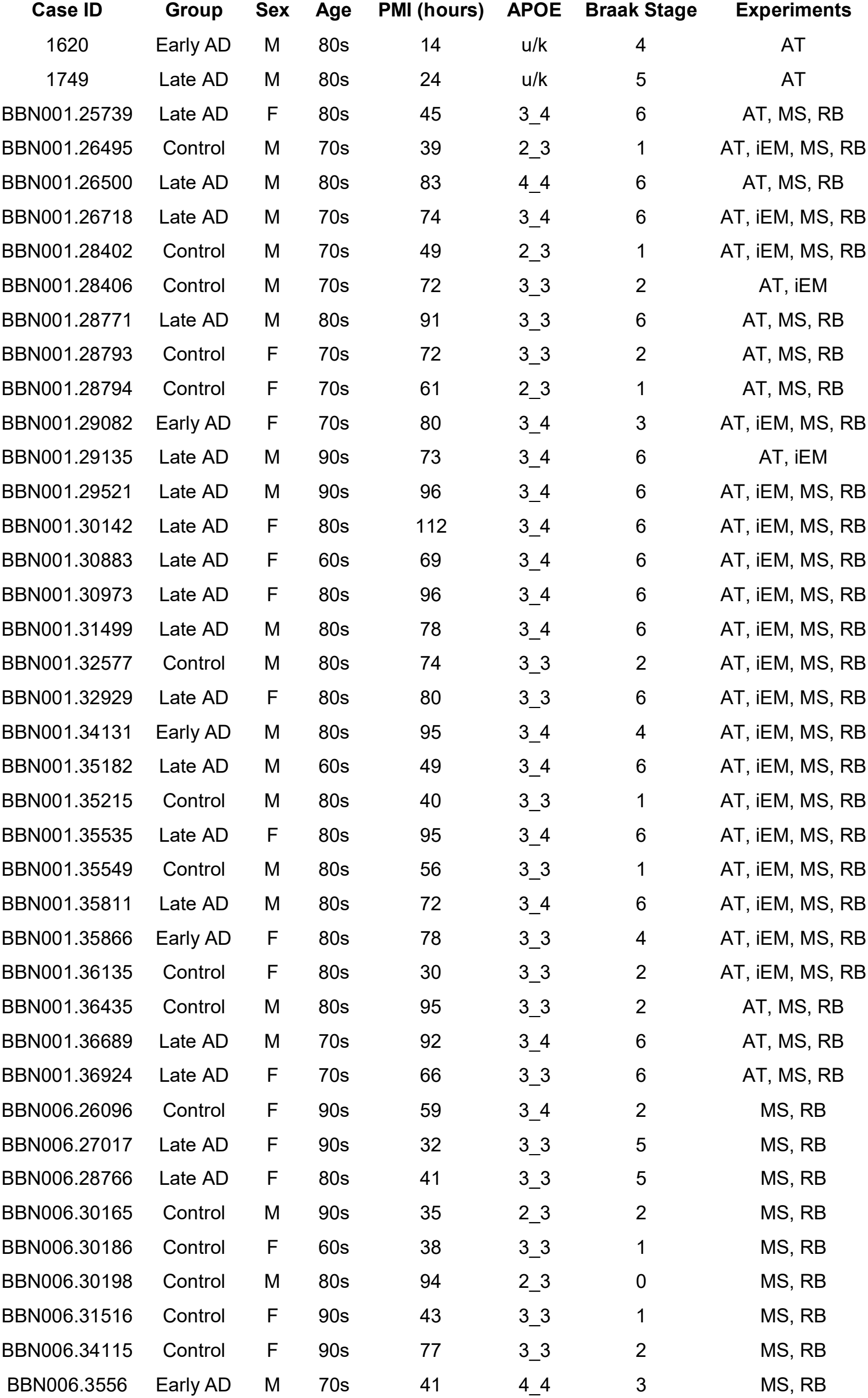
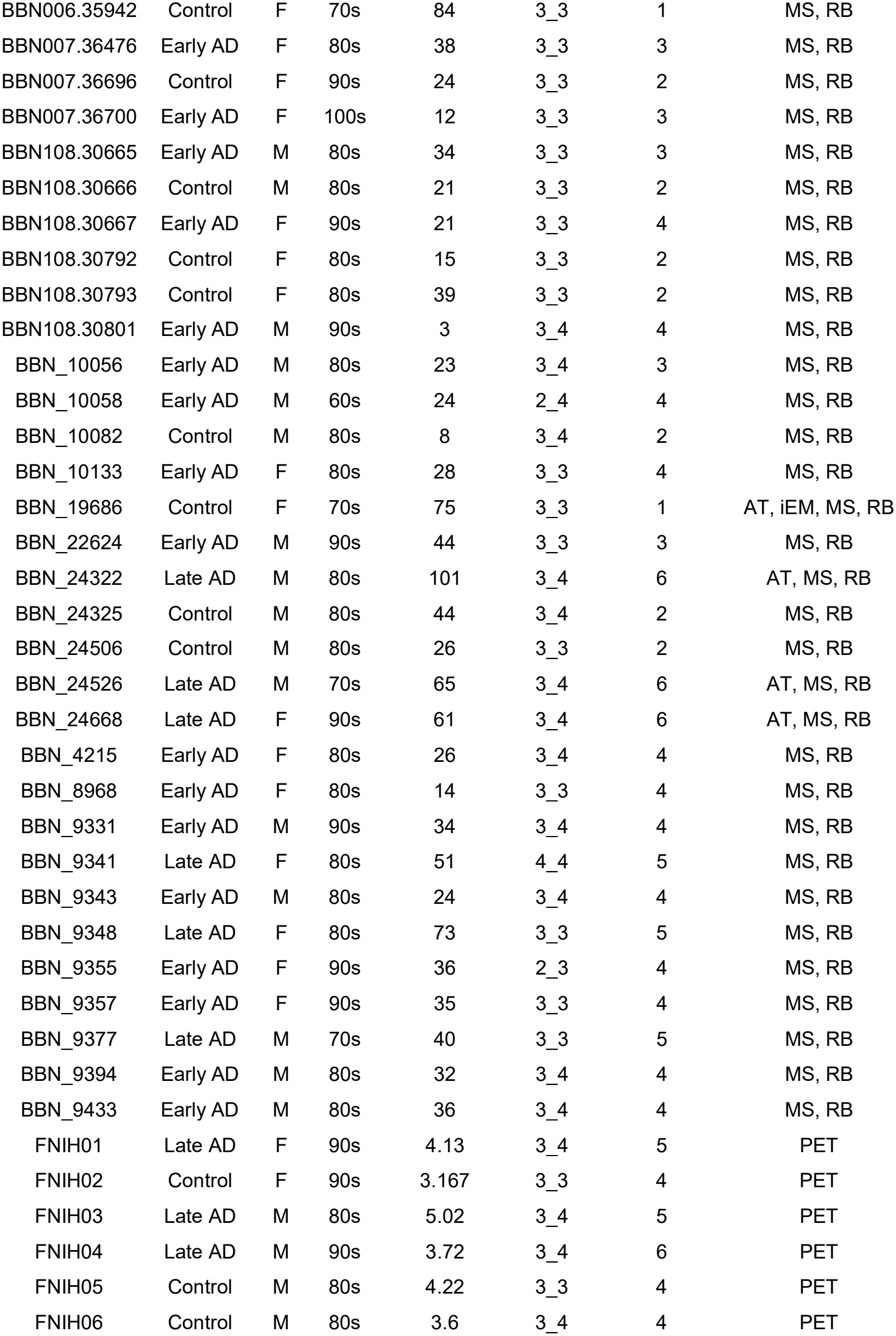
Details of all tissue donors in the study. u/k = unknown.

### Tissue preparation for array tomography and electron microscopy

Brain tissue samples were acquired post-autopsy, cut into 1 mm x 1 mm x 5 mm blocks, fixed and embedded as previously described^19^. In short, fresh tissue blocks were fixed in 4% paraformaldehyde, dehydrated with ascending ethanol, then embedded in London Resin White and baked at 56°C until set. Embedded tissue was cut into 70 nm serial sectioned ribbons using a diamond knife (Histo Jumbo T-1513 and HI 9140, DiATOME Knives) fitted to an ultramicrotome (EM UC7, Leica) and mounted onto cover-glass for storage at room temperature (RT) for array tomography. 50 nm sections were mounted on carbon/formvar covered nickel grids (S162N1, Agar Scientific) for immuno-electron microscopy.

### Tissue preparation for mass spectrometry and radioligand binding

Both total tissue homogenate and synaptoneurosome fractions were prepared using frozen brain tissue samples as previously described^35^ with some minor adjustments. Briefly, tissue weight ranges from approximately 100-1000 mg were homogenised in a glass-Teflon homogeniser with 1 mL ice-cold buffer A (25 mmol/L HEPES [pH 7.5], 120 mmol/L NaCl, 5 mmol/L KCl, 1 mmol/L MgCl2, and 2 mmol/L CaCl2) supplemented with protease inhibitors (Roche complete mini tablets), and phosphatase inhibitors (Merck Millipore). Homogenate was passed through an 80 μm nylon net filter (Millipore) to remove tissue debris. A 300 μL aliquot was retained and split into three and stored at –80 °C for subsequent protein extraction. One portion was kept for in-house analysis at the University of Edinburgh, one was sent to Perceptive for radioligand binding assays, and the third was sent to the University of Gothenburg for targeted mass spectrometry. To prepare filtered synaptoneurosomes, the remaining homogenate was passed through a Millex-SV 5 μm membrane filter (Millipore). This aliquot was equally split into three and centrifuged at 1000 × g for 5 minutes. The pellets were washed once with buffer A and centrifuged again, yielding three synaptoneurosome pellets. Pellets were stored at –80 °C for synaptoneurosome protein extraction (SN). Portions were retained for in-house analysis and distributed to Perceptive and the University of Gothenburg for further analyses. For in-house processing, both total homogenate pellets (THp) and synaptoneurosome pellets (SNp) aliquots were reconstituted and homogenised with 500 µl ice-cold buffer A (100 mmol/L Tris-HCl, supplemented with protease inhibitor cocktail; Thermo Scientific). Homogenates were centrifuged at 17,000 g for 20 minutes. The supernatant was removed and split into two further aliquots, one for ELISA (TH 400 μL; SN 350 μL) and one for Western blot (TH 200; SN 150 μL). SDS (4% w/v) was added to Western blot aliquots. All aliquots were stored in fresh Lo-Bind tubes (Sigma-Aldrich) at –70°C. Protein quantification was carried out using the micro Bicinchoninic acid assay (Pierce, UK) according to the manufacturer’s guidelines.

### Array tomography: immunohistochemistry staining and imaging

Staining was conducted in batches by brain region, with each batch containing cases from both sexes and diagnostic groups. An entorhinal cortex control case was included in every batch to control imaging and analysis parameters across regions. Ribbons were outlined with an Advanced PAP pen (Merck) and stored in a light-protected humidified staining container for the duration of the IHC. 1xTBS washes were used at the beginning and end of staining as well as in-between all reagent/antibody applications. Ribbons were rehydrated with 50 mmol/L glycine solution for 10 minutes and blocked with 0.1% fish skin gelatin and 0.05% Tween-20 in 1xTBS solution for 30 minutes at RT. Ribbons were incubated with primary antibodies (Rabbit Anti-SV2A: 1/50, RRID: AB_1080135) overnight at 4°C and then with secondary antibodies (Donkey Anti-Rabbit IgG [Alexa Fluor® 594]: 1/50, RRID: AB_141637) for 45 minutes, a direct label antibody (Recombinant Alexa Fluor® 488 Anti-Synaptophysin antibody [YE269]: 1/200, RRID: AB_2922671) for 1 hour and DAPI solution (1/10,000 FROM 5mg/ml stock solution: D9542) for 30 minutes at RT. All antibodies applied were diluted in blocking solution. Lastly, the cover-glass supporting the ribbons were mounted onto PolysineTM Adhesion Slides using ShandonTM Immu-Mount. Images were acquired on Leica true confocal scanning (TCS) SP8 confocal (with software Leica application suite X 3.5.7.23225) with a 63x/1.4 numerical aperture objective. Two non-overlapping regions of interest (ROIs) were identified per ribbon; a biological landmark (DAPI) was used for orientation, and 14-25 serial sections were imaged. In-house custom MATLAB and ImageJ macros were used for all image processing and analyses (available: https://github.com/arraytomographyusers/Array_tomography_analysis_tool). Serial images of each ROI were combined into three-dimensional z-stacks using ImageJ (FIJI; automated ijm macro) and subjected to rigid and affine alignment (MATLAB version v2022a; Reference channel: DAPI). Image stacks were blinded and individually quality-controlled to exclude imaging artefacts, errors and/or damaged tissue sections from the analyses. The DAPI channel was removed from the analyses at this point. An auto-local thresholding algorithm was used to segment the greyscale-aligned image stacks from each channel into a binary format and remove objects present in <2 sections. Segmentation parameters were optimised per channel for each brain region, then held constant across staining batches unless individual stacks’ quality required independent segmentation to ensure true puncta capturing. Image processing and analyses were performed blind to the case ID via an ImageJ plugin. Segmented images were passed through density, colocalization and intensity scripts (MATLAB and Python) to determine object density within the neuropil, colocalization between channels and intensity of object staining per channel. Objects were required to have a 25% overlap in 3D volume to be considered colocalised.

### Immunogold electron microscopy

Nickel grids containing 50 nm thick tissue sections were incubated in 1% sodium borohydride in 0.1 M PB (5 minutes) and 50mmol/L glycine in 0.1 M PB (10 minutes). Thereafter, grids were blocked with 0.1% BSA, 0.1% fish skin gelatin, and 0.05% Tween in 0.2 M PB (1 hour) at RT. Grids were incubated with primary antibodies (Rabbit anti-SV2A primary antibody [1:10, RRID: AB_1080135]) overnight at 4°C and then with secondary antibodies (Goat anti-rabbit 10 nm gold-conjugated secondary antibody [1:50, AB39601, Abcam]) for 90 minutes at RT. Grids were then fixed in 2.5% glutaraldehyde in 0.2 M PB (15 minutes) and 0.1% osmium tetroxide (20 minutes) and washed with ddH2O (3 x 5 minutes). All antibodies were diluted in antibody dilution buffer (0.1% BSA, 150 mmol/L sodium chloride in 0.2 M PB, pH 7.4), and grids were washed thoroughly (6 × 0.2 M PB) at the start, end, and between reagent/antibody applications. Negative control grids underwent incubation with 3% uranyl acetate in 50% ethanol (15 minutes) and 3% lead citrate in ddH2O (150 seconds) and washed with ddH2O (3 x 5 minutes) between steps, all in a carbon dioxide free environment. Images were obtained using a Transmission Electron Microscope (JEM-1400 Plus, JOEL) and visualised in FIJI ImageJ (Version 1.44). For each synapse identified by morphology (containing an electron dense postsynaptic density opposed to a presynaptic terminal with at least 3 synaptic vesicles), the number of gold particles in the presynapse was counted.

### Radioligand Binding Assays

Human brain homogenate samples were prepared as 100 µL crude homogenates, or synaptoneurosome pellets which were resuspended in 110 µL assay buffer (50 mmol/L Tris, 140 mmol/L NaCl, 1.5 mmol/L MgCl_2_, 5 mmol/L KCl, 1.5 mmol/L CaCl_2_, pH 7.4, 23 °C). Protein concentrations were determined by BCA assay (Pierce BCA kit) and homogenates were stored at –80 C until required.

Homogenate samples and resuspended pellets were thawed and prepared in assay buffer to a concentration of either 50 µg/ml protein (crude homogenates) or 10 µg/ml protein (synaptoneurosomes) and incubated with 0.3 – 100 nM [^3^H]SynVest-1 (RC Tritec AG, Switzerland) for 120 minutes at room temperature. The specific binding component was determined by incubating homogenate in the presence of radioligand with a saturating concentration of Levetiracetam (1 mM), to yield a measure of non-specific binding. Assays were terminated by filtration through Whatman GF/B filters and washed with ice-cold wash buffer (50 mmol/L Tris, 1.4 mmol/L MgCl_2_, pH 7.4, 4 °C). Radioactivity associated with the filters was measured by beta counting using Ultima Gold Scintillation Cocktail. Radioactivity, measured as disintegrations per minute (DPM) were corrected for protein concentration to provide counts for total and non-specific binding at each radioligand concentration, expressed as fmol/mg protein. Furthermore, total homogenates were adjusted for crude tissue weight, with specific binding expressed as fmol/mg tissue. Specific binding was calculated as total binding minus non-specific binding. The maximal binding sites (Bmax, fmol/mg protein), and binding affinity (Kd, nM) were determined for each homogenate using GraphPad Prism v10 by curve fitting a non-linear one-site binding model.

### Targeted Mass Spectrometry

Total homogenates and synaptoneurosome samples were prepared for targeted mass spectrometry by reconstituting them in 2.5% sodium deoxycholate (DOC) in 50mmol/L NH4HCO3, followed by vortexing and centrifugation at 14,000 g for 10 minutes at 20°C. The protein concentration in the supernatant was determined with micro bicinchoninic acid assay and the samples were frozen at –80°C pending analysis. Prior to analysis brain extracts were thawed, vortexed and centrifuged at 14,000 g for 10 minutes at 20°C. Individual aliquots (25µl) of each sample´s supernatant was diluted to 0.3 mg/mL in 2.5% sodium deoxycholate (DOC) in 50 mmol/L NH4HCO3. 10 µg of protein was mixed with heavy isotope labelled standards, digested and desalted. Quantitation was performed on a micro-flow LC-SRM-MS system (6495C Triple Quadrupole LC/MS system, Agilent Technologies). A panel of 30 proteins (Ref excel MS_UoG_Uniprot) was quantified during a 45-min gradient. Quality control samples were injected periodically to monitor performance.

### Multiplex Biomarker Analysis

Analysis of several dementia-associated proteins including tau, pTau231, neurogranin, NF-H, S100B and TDP-43 was performed using a multiplex human 16-plex bead immunoassay (Human ProcartaPlex 16-Plex PPX-16-MXT16RC, full list of targets included alpha-synuclein; amyloid beta 1-40 & 1-42; BDNF; IL-13; NCAM-1; neurogranin; NF-H; PDGF-BB; S100B; TDP-43; TNF-alpha; TNF-beta; YKL-40; total tau and pTau231). Standards and reagents were all prepared according to manufactures’ recommendations (Invitrogen ProcartaPlex manual). Samples (REF Demographics table here) were diluted to 1/200 concentration and run in singlet form. 25 µl of sample, standards or blanks was loaded onto the supplied 96-well plate along with 25 µl of assay buffer. The plate was incubated for 2 hours with antibody-coupled magnetic beads. The rest of the protocol followed standard ELISA conditions. The plate was analysed using a Luminex 200 plate reader and data was generated using xPONENT software. Generated data were further analysed using R script (R version 4.1.1, Ref: Multiplex_Biomarker_Analysis_Script).

### Post-mortem studies Statistical analyses

Group comparisons were conducted using linear models or linear mixed-effects models, with Cohort, Region, Sex, Post-mortem interval (PMI) included as fixed effects. Tissue donor (case) was included as a random effect to account for multiple measurements per individual, as previously described ^35^. Model assumptions were tested by examining residual plots.

When model assumptions were not met, data were transformed via Tukey’s Ladder of Power. Analysis of variance (ANOVA) with Satterthwaite’s approximation for denominator degrees of freedom was applied to the models, followed by post hoc pairwise comparisons with Tukey adjustment. Spearman’s correlations were performed for correlation analyses. All statistical analyses were performed in R (version 4.5.2) using RStudio. Scripts were developed with support from Microsoft Copilot and Claude via ELM (EDINA, University of Edinburgh). Data spreadsheets and full analysis scripts containing details for each analysis (including random effects structure, multiple comparison strategies, which outcomes were Tukey transformed for analysis, package versions, etc) are available on the University of Edinburgh DataShare repository (DOI supplied at acceptance for final dataset).

### MRI acquisition and analysis

MRI acquisition: MRI scans were acquired at Banner Alzheimer’s Institute (BAI) on a GE Signa 750 3T scanner using a modified ADNI4 protocol lasting approximately 1 hour. The protocol included an isotropic 3D T1-weighted BRAVO acquisition.

MRI analysis: The T1w MR images were processed using SPM12 (https://www.fil.ion.ucl.ac.uk/spm/). to correct for MR field bias, apply denoising, extract the brain, and generate brain white-matter (WM), gray-matter and CSF mask for each subject based on SPM12 tissue probability maps. ITK-SNAP (version 4.2.2) ^41^ was used to manually segment the following regions of interest (ROIs) according to anatomical hallmarks provided by the autopsy team for each subject: entorhinal cortex (EC), centrum semiovale, and cerebellum. This manual segmentation process allowed for the identification of specific anatomical structures and ensured consistency across subjects. For the EC, grey-matter masking was applied to retain only the voxels with tissue probability values greater than 0.9 to avoid spill-over effects. A 2mL WM reference ROI (2mL WM) was also generated by binarising, smoothing, and thresholding the SPM12 WM tissue probability mask^42^.

### PET imaging and analysis

PET scans were acquired at Banner Alzheimer’s Institute (BAI) on a GE Discovery MI-DR PET/CT scanner. Participants received 185 MBq (5 mCi) bolus injection of the investigational SV2A tracer [18F]SynVesT-1. Dynamic PET scans were acquired for 70 minutes from the start of injection using the established FNIH framing schedule (4×15s, 4×30s, 5×60s, 4×180s, 10×300s). Scanner time also included an additional 2-5 minutes for low-dose attenuation correction CT^40^.

For PET Image Analysis: Dynamic PET data underwent several processing steps. Firstly, motion correction was applied to the dynamic frames by linearly registering each frame to a 0-10 minute summed PET image using SPM12 (Wellcome Trust Centre for Neuroimaging, University College London: https://www.fil.ion.ucl.ac.uk/spm/). This step minimised the effects of subject movement during the scan. Subsequently, the 0-10 minute summed PET image was co-registered to the subject’s MRI scan using SPM12. The resulting transformation matrix was then applied to each dynamic frame, thereby aligning the PET data with the subject’s anatomical information from the MRI. A 40-60 minute summed PET image was computed from the motion-corrected and registered data. This image represented the average distribution of radioactivity over the specified time period and was used for further analysis. To quantify radioactivity, the defined ROIs were applied to the 40-60-minute summed PET image to compute the mean radioactivity within each region. Each subject’s tracer dose and weight were used to compute a standardized uptake value (SUV) for each 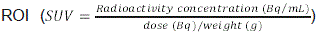. SUVR values and images were computed by dividing each ROI or voxel SUV by the mean SUV calculated in each reference region (CB and 2mL WM), which were used for subsequent statistical analysis and interpretation of the results. By employing these image processing and analysis techniques, this study aimed to accurately and reliably quantify the distribution of radioactivity in specific regions of interest, while accounting for subject movement and anatomical variability. Where large movement artefacts were present, participant PET imaging data were excluded from analysis (excluded: Case_ID = FNIH04).

## Data Availability

Data spreadsheets and full analysis scripts containing details for each analysis (including random effects structure, multiple comparison strategies, which outcomes were Tukey transformed for analysis, package versions, etc) will be available on the University of Edinburgh DataShare repository upon final acceptance for publication.

## Acknowledgements

We are deeply grateful to the research participants who generously volunteered their time, commitment, and, ultimately, the donation of their tissues to this project. This work would not have been possible without their invaluable contributions. Thanks also to Alzheimer Scotland, both for funding the brain and tissue bank and for facilitating inspiring input from people with lived experience of Alzheimer’s disease.

## References

1. Terry, R. D. et al. Physical basis of cognitive alterations in Alzheimer’s disease: synapse loss is the major correlate of cognitive impairment. Ann. Neurol. 30, 572–580 (1991).

2. DeKosky, S. T., Scheff, S. W. & Styren, S. D. Structural correlates of cognition in dementia: quantification and assessment of synapse change. Neurodegeneration 5, 417–421 (1996).

3. Tzioras, M., McGeachan, R. I., Durrant, C. S. & Spires-Jones, T. L. Synaptic degeneration in Alzheimer disease. Nat Rev Neurol 19, 19–38 (2023).

4. Perez-Nievas, B. G. et al. Dissecting phenotypic traits linked to human resilience to Alzheimer’s pathology. Brain 136, 2510–2526 (2013).

5. Colom-Cadena, M. et al. The clinical promise of biomarkers of synapse damage or loss in Alzheimer’s disease. Alzheimers Res Ther 12, 21 (2020).

6. Finnema, S. J. et al. Imaging synaptic density in the living human brain. Sci Transl Med 8, 348ra96 (2016).

7. Mecca, A. P. et al. In vivo measurement of widespread synaptic loss in Alzheimer’s disease with SV2A PET. Alzheimer’s & Dementia 16, 974–982 (2020).

8. Chen, M.-K. et al. Assessing Synaptic Density in Alzheimer Disease With Synaptic Vesicle Glycoprotein 2A Positron Emission Tomographic Imaging. JAMA Neurology 75, 1215–1224 (2018).

9. Mecca, A. P. et al. Association of entorhinal cortical tau deposition and hippocampal synaptic density in older individuals with normal cognition and early Alzheimer’s disease. Neurobiol Aging 111, 44–53 (2022).

10. Vanderlinden, G. et al. Spatial decrease of synaptic density in amnestic mild cognitive impairment follows the tau build-up pattern. Mol Psychiatry 27, 4244– 4251 (2022).

11. Giorgio, J. et al. Imaging Synaptic Density in Aging and Alzheimer Disease with [18F]SynVesT-1. J Nucl Med 66, 620–625 (2025).

12. Mecca, A. P. et al. Synaptic density and cognitive performance in Alzheimer’s disease: A PET imaging study with [11 C]UCB-J. Alzheimers Dement 18, 2527– 2536 (2022).

13. Howes, O., Marcinkowska, J., Turkheimer, F. E. & Carr, R. Synaptic changes in psychiatric and neurological disorders: state-of-the art of in vivo imaging. Neuropsychopharmacology 50, 164–183 (2024).

14. Bavarsad, M. S. et al. Comprehensive Mapping of Synaptic Vesicle Protein 2A (SV2A) in Health and Neurodegenerative Diseases: A Comparative Analysis with Synaptophysin and Ground Truth for PET Imaging Interpretation. Acta Neuropathol 148, 58 (2024).

15. Kumar, A., Scarpa, M. & Nordberg, A. Tracing synaptic loss in Alzheimer’s brain with SV2A PET-tracer UCB-J. Alzheimer’s & Dementia 20, 2589–2605 (2024).

16. Liu, Y. et al. Chromogranin A promotes the pathological conversion of α-synuclein at the synapse in Parkinson’s disease. Cell Rep 44, 116562 (2025).

17. Frigerio, I. et al. Regional differences in synaptic degeneration are linked to alpha-synuclein burden and axonal damage in Parkinson’s disease and dementia with Lewy bodies. Acta Neuropathol Commun 12, 4 (2024).

18. Wong, T. et al. SV2A is expressed in synapse subpopulations in mouse and human brain: implications for PET radiotracer studies. Wellcome Open Res 10, 415 (2025).

19. Kay, K. R. et al. Studying synapses in human brain with array tomography and electron microscopy. Nat Protoc 8, 1366–1380 (2013).

20. Micheva, K. D. & Smith, S. J. Array tomography: a new tool for imaging the molecular architecture and ultrastructure of neural circuits. Neuron 55, 25–36 (2007).

21. McGeachan, R. I. et al. Evidence for trans-synaptic propagation of oligomeric tau in human progressive supranuclear palsy. Nat Neurosci 28, 1622–1634 (2025).

22. DiFilippo, A. H. et al. Examining the association between synaptic density and neurofibrillary tau among cognitively impaired and unimpaired older adults with and without Alzheimer’s disease pathology. Alzheimers Dement 21, e70321 (2025).

23. Malpetti, M. et al. Synaptic Loss in Frontotemporal Dementia Revealed by [ 11C]UCB-J Positron Emission Tomography. Ann Neurol 93, 142–154 (2023).

24. Holland, N. et al. Synaptic Loss in Primary Tauopathies Revealed by [11C]UCB-J Positron Emission Tomography. Movement Disorders 35, 1834–1842 (2020).

25. Holland, N. et al. Longitudinal Synaptic Loss in Primary Tauopathies: An In Vivo [11C]UCB-J Positron Emission Tomography Study. Movement Disorders 38, 1316–1326 (2023).

26. Beauchamp, L. C. et al. Using 18F-AV-133 VMAT2 PET Imaging to Monitor Progressive Nigrostriatal Degeneration in Parkinson Disease. Neurology 101, e2314–e2324 (2023).

27. Sadabad, F. E. et al. Measuring Dopamine Transporter Availability and Synaptic Density in Parkinson’s Disease: A Dual-Tracer Positron Emission Tomography Imaging Study. Movement Disorders 40, 2678–2687 (2025).

28. Nilsson, J., et al. Associations between fluid biomarkers and PET imaging ([11C]UCB-J) of synaptic pathology in Alzheimer’s disease. Alzheimer’s & Dementia 21, e70403 (2025).

29. Tang, Y., Nyengaard, J. R., De Groot, D. M. G. & Gundersen, H. J. G. Total regional and global number of synapses in the human brain neocortex. Synapse 41, 258–273 (2001).

30. Lu, Y. et al. Partial volume correction analysis for 11C-UCB-J PET studies of Alzheimer’s disease. Neuroimage 238, 118248 (2021).

31. Luan, Y. et al. Synaptic density and tau pathology in Alzheimer’s disease: a dual role in susceptibility and degeneration. Brain awaf425 (2025) doi:10.1093/brain/awaf425.

32. Wang, J., et al. Prediction of longitudinal synaptic loss in Alzheimer’s disease using tau PET and plasma biomarkers. Alzheimer’s & Dementia 21, e70333 (2025).

33. O’Dell, R. S. et al. Association of Aβ deposition and regional synaptic density in early Alzheimer’s disease: a PET imaging study with [11C]UCB-J. Alz Res Therapy 13, 11 (2021).

34. Colom-Cadena, M. et al. Synaptic oligomeric tau in Alzheimer’s disease — A potential culprit in the spread of tau pathology through the brain. Neuron 111, 2170–2183.e6 (2023).

35. King, D. et al. Synaptic resilience is associated with maintained cognition during ageing. Alzheimers Dement 19, 2560–2574 (2023).

36. Jackson, R. J. et al. Clusterin accumulates in synapses in Alzheimer’s disease and is increased in apolipoprotein E4 carriers. Brain Commun 1, fcz003 (2019).

37. Koffie, R. M. et al. Apolipoprotein E4 effects in Alzheimer’s disease are mediated by synaptotoxic oligomeric amyloid-β. Brain 135, 2155–2168 (2012).

38. Silva, J. M. et al. The loss of Tau in the adult brain triggers neuroplastic, epigenetic and behavioral deficits. 2026.01.21.700784 Preprint at 10.64898/2026.01.21.700784 (2026).

39. Kent, S. A., Spires-Jones, T. L. & Durrant, C. S. The physiological roles of tau and Aβ: implications for Alzheimer’s disease pathology and therapeutics. Acta Neuropathol 140, 417–447 (2020).

40. Beach, T. G. et al. Arizona Study of Aging and Neurodegenerative Disorders and Brain and Body Donation Program. Neuropathology 35, 354–389 (2015).

41. Yushkevich, P. A. et al. User-guided 3D active contour segmentation of anatomical structures: significantly improved efficiency and reliability. Neuroimage 31, 1116–1128 (2006).

42. Rossano, S. et al. Assessment of a white matter reference region for 11C-UCB-J PET quantification. J Cereb Blood Flow Metab 40, 1890–1901 (2020).

